# Estimating the Potential Impact of *Shigella* Vaccines on Moderate-to-Severe Diarrhea and Linear Growth Among Children Under Five in Kenya, Mali, and The Gambia: A Multi-Cohort Counterfactual Simulation Study

**DOI:** 10.64898/2026.12.26.26371505

**Authors:** Billy Ogwel, Alex O. Awuor, Brian O. Onyando, M. Jahangir Hossain, Milagritos Tapia, Stephanie A. Brennhofer, Samba Sow, Karen L. Kotloff, Patricia B. Pavlinac, Richard Omore, Elizabeth T Rogawski McQuade

**Author notes:** These authors contributed equally to this work as joint senior authors (Richard Omore, Elizabeth T Rogawski McQuade). **Correspondence**: Billy Ogwel; KEMRI-CGHR, P.O Box 1578-40100, Kisumu, Kenya.

## Abstract

**Background:** Although several *Shigella* vaccine candidates are in clinical development, evidence on their potential population-level impact, particularly on child growth, remains limited. We estimated the potential impact of hypothetical *Shigella* vaccines on moderate-to-severe diarrhea (MSD) and growth outcomes among children under five in Kenya, Mali, and The Gambia.

**Methods:** We conducted a Monte Carlo counterfactual simulation using individual-level data from 9,487 children enrolled in the Global Enteric Multicenter Study (2007-2011), the Vaccine Impact on Diarrhea in Africa (2015–2018), and Enterics for Global Health *Shigella* Study (2022– 2024). A hypothetical two-dose vaccine, administered at 6 and 9 months, was modelled with mean efficacy of 60%, with protection beginning 14 days after the second dose. The primary scenario assumed 100% coverage. We estimated absolute and relative reductions in all-cause MSD, *Shigella*-attributable, and severe *Shigella*-attributable MSD. Potential effects on height-for-age z-score (HAZ) /length-for-age z-score (LAZ) and stunting were also assessed. Sensitivity analyses examined alternative assumptions for efficacy, coverage, vaccination timing, and severity attenuation.

**Results:** Under the primary scenario, all-cause MSD incidence decreased from 3.39 to 2.89 episodes per 100 child-years, a reduction of 14.69% (95% simulation interval [SI]: 8.70–19.88). *Shigella*-attributable MSD declined from 0.84 to 0.0.34 episodes per 100 child-years, corresponding to a 59.62% reduction (95% SI: 35.39-80.52). *Shigella*-attributable severe MSD decreased from 0.15 to 0.05 episodes per 100 child-years, a 67.26% reduction (95% SI: 37.54– 87.61). The largest absolute reductions generally occurred among children aged 12–23 months. Site-specific relative reductions in *Shigella*-attributable MSD were comparable (approximately 56–57%), although absolute benefits varied with largest reductions reported in The Gambia. Mean HAZ remained unchanged, while stunting prevalence decreased marginally from 26.17% to 26.04%. Vaccine impact was sensitive to efficacy, coverage, and vaccination timing; reducing efficacy to 40% or coverage to 60% attenuated the projected reductions.

**Conclusion:** A *Shigella* vaccine could substantially reduce *Shigella*-attributable and severe diarrheal morbidity, with additional benefits for all-cause MSD. However, meaningful population-level impact will depend on vaccine efficacy and timely, high-coverage delivery. Short-term growth benefits are likely to be limited, supporting integration of vaccination with broader child nutrition and infection-prevention interventions. These findings provide country-specific evidence to inform future vaccine development and introduction strategies.

## Introduction

*Shigella* species, predominantly *Shigella flexneri* and *Shigella sonnei,* remain the leading bacterial cause of diarrheal mortality and severe illness in young children, with a disproportionate burden in low- and middle-income countries (LMICs), particularly in sub-Saharan Africa and South Asia. The Global Burden of Disease Study 1990–2016 reported over 60,000 deaths attributed to shigellosis among children < 5 years annually [1]. Contemporaneous estimates from the Enterics for Global Health (EFGH) study reports adjusted incidence ranging between 3.5 to 26.9 episodes per 100 child-years across 7 LMIC settings [2]. *Shigella* diarrhea also places an immense financial burden on healthcare systems and households, with the average cost per episode across all EFGH study sites estimated at ∼US$9 and US$44 for outpatient and inpatient care, respectively [3]. Beyond its acute clinical consequences, repeated or prolonged enteric infections during the first years of life may contribute to impaired linear growth, undernutrition and increased vulnerability to subMsequent illness. The alarming rise of multi-drug resistant (MDR) and extensively drug-resistant (XDR) *Shigella* isolates especially in South Asia further restricts empirical antibiotic treatment options, accelerating care costs and escalating the global threat of antimicrobial resistance (AMR) [4,5]. Given the accelerating threat of AMR and the operational limitations of water, sanitation, and hygiene (WASH) interventions in LMICs, an effective *Shigella* vaccine is acknowledged as a global public health priority [6]. While no licensed *Shigella* vaccine is currently available, multiple *Shigella* vaccine candidates are in advanced stages of clinical development [7,8], heightening the urgency for robust, context-specific estimates of their potential public health impact. There is limited evidence in most LMICs including Kenya, Mali and The Gambia of the expected impact of *Shigella* vaccination on both diarrheal disease burden and downstream nutritional outcomes such as stunting. Furthermore, evaluating the population-level impact of a future *Shigella* vaccine presents distinct epidemiological challenges [9]. Clinical trials primarily assess laboratory-confirmed, pathogen-specific outcomes in targeted cohorts and are often underpowered to detect secondary reductions in all-cause diarrhea across heterogeneous populations. Yet, in endemic LMIC settings, preventing severe *Shigella* episodes may also reduce broader diarrheal morbidity.

Nevertheless, in endemic LMIC settings, where *Shigella* contributes substantially to diarrheal disease burden, preventing *Shigella*-attributable episodes could translate into a measurable reduction in overall diarrheal morbidity. This expected benefit reflects the prevention of a proportion of all-cause diarrheal episodes attributable to *Shigella*, rather than non-specific vaccine effects or cross-protection against other enteric pathogens. Similarly, linear growth is multifactorial; quantifying the potential impact of preventing diarrheal episodes on HAZ trajectories and stunting requires longitudinal follow-up across critical developmental periods (6– 59 months) [10,11].

In the absence of trial or post-licensure data, counterfactual modelling using high-quality observational data provides an important approach to estimating the potential impact of vaccination under plausible assumptions about vaccine efficacy, timing, and coverage [6]. Such estimates can inform national immunization policy, investment decisions, and vaccine demand generation.

Previous modelling studies have demonstrated the potential public health and economic benefits of *Shigella* vaccination, including reductions in diarrheal disease, mortality, antibiotic use, bystander pathogen exposure, and childhood stunting across low- and middle-income countries (LMICs) [11–14]. These studies have provided important evidence to inform the public health value proposition for *Shigella* vaccines, including their potential benefits beyond the prevention of acute disease. However, important evidence gaps remain. Global models have provided broad estimates of vaccine impact across multiple countries [12,13], while other simulations have focused on specific outcomes, such as antibiotic use and bystander pathogen exposure reductions [14] or the implications of vaccination for linear growth and clinical trial design [11]. Furthermore, although previous studies have incorporated growth outcomes, the extent to which preventing *Shigella*-associated diarrheal episodes translates into measurable improvements in population-level linear growth remains uncertain. The 2022 expert consultation on the public health value proposition for *Shigella* vaccines specifically highlighted the need for broader assessment of linear growth outcomes and further evidence on the potential long-term benefits of vaccination [10]. Against this background, our study extends existing modelling evidence by integrating pooled individual- and episode-level data from GEMS, VIDA, and EFGH to estimate the potential impact of a hypothetical two-dose vaccine on all-cause moderate-to-severe diarrhea (MSD), *Shigella*-attributable, and severe *Shigella*-attributable MSD, alongside child growth outcomes using a Monte Carlo-based counterfactual simulation. By providing site- and age-specific estimates for Kenya, Mali, and The Gambia, we offer context-specific evidence on the potential benefits of vaccination.

## Methods

### Study Design and Data Sources

The analysis combined individual-level data from three studies: the Global Enteric Multicenter Study (GEMS-2007-2011), the Vaccine Impact on Diarrhea in Africa (VIDA-2015-2018) study, and the EFGH study (2022-2024). The underlying designs and methods for GEMS, VIDA, and EFGH have been previously described [15–18]. GEMS and VIDA were case-control studies that used similar methodologies to recruit children under five years of age seeking care for MSD. Moderate-to-severe diarrhea (MSD) was defined as children aged 0–59 months presenting with diarrhea (defined as ≥ 3 looser-than-normal stools within 24 hours) that began within the past 7 days after ≥7 diarrhea-free days and had ≥ 1 of the following: sunken eyes, poor skin turgor, dysentery, required intravenous rehydration, or hospitalization. We also restricted EFGH, which enrolled all children aged 6–35 months presenting with diarrhea, to children who met the MSD criteria. Data from participating sites in Kenya, Mali, and The Gambia, whose study sites have been detailed elsewhere [19–22], were included. Three linked datasets were assembled for the analysis: a child-level dataset containing demographic characteristics, enrollment information, and follow-up measurements; an episode-level dataset containing diarrheal episode characteristics, *Shigella* attribution, and disease severity; and an aggregate person-time dataset containing person-years of observation stratified by study, site, and age category. Children were included if they had valid dates of birth, enrollment, and follow-up, with follow-up extending beyond enrollment. Data from these primary sources were accessed on 13 November 2026 for the present analysis.

### Shigella Attribution and Disease Severity

*Shigella* attribution was defined using molecular diagnostic with episodes classified as *Shigella*-attributed when the quantitative PCR cycle threshold (Ct) for the *Shigella*/EIEC target was < 29.4 on whole stool samples in GEMS and VIDA [23]. In EFGH, the corresponding threshold was < 29.5 on rectal swabs [23]. Episodes with missing attribution information were excluded from the analysis. Disease severity was assessed using the 17-point modified Vesikari severity score with episodes having a severity score of ≥11 were classified as severe, whereas those with a score < 11 were classified as non-severe [24].

### Descriptive Analysis of Diarrheal Disease Burden

We summarized the observed diarrheal disease burden by study and age category including total number of diarrheal episodes, the number and proportion attributed to *Shigella*, and the number and proportion of *Shigella*-attributed episodes classified as severe or non-severe, number and proportion of stunting.

### Person-time and Incidence Estimation

Person-time denominators were obtained from aggregate, study-, site-, and age-specific datasets and expressed in child-years of observation. For GEMS and VIDA, denominators were derived from demographic surveillance system (DSS) estimates of person-time, stratified by study site and age group. For EFGH, age- and country-specific denominators were estimated from population enumeration data. Raw denominators were weighted by the inverse predicted probability of cluster completion, estimated using a weighted logistic regression model with country population as a predictor, and by the enumeration weights. Weighted denominators were then summed by country and age group and harmonized across studies into the age categories 0–11, 12–23, and 24–59 months. The resulting person-time estimates were combined to provide the denominators for incidence calculations. Incidence rates were calculated by dividing the number of observed episodes by the corresponding person-years and multiplying by 100. Rates were expressed as episodes per 100 child-years. Incidence was estimated for all-cause MSD, *Shigella*-attributed MSD, and severe *Shigella*-attributed MSD.

### Vaccine Impact Simulation

We developed a Monte Carlo simulation to estimate the potential impact of vaccination on MSD incidence. The simulation incorporated uncertainty in the study population, vaccine efficacy, vaccination coverage, and episode-level vaccine protection. Uncertainty in the underlying study population was incorporated through stratified, child-level bootstrap resampling. Within each iteration, children were sampled with replacement separately within each study and recruitment site. All MSD episodes belonging to each sampled child were retained, ensuring that the correlation between multiple episodes from the same child was preserved. Unique identifiers were assigned to bootstrap-sampled children to distinguish repeated selections of the same individual. The aggregate person-time denominators were treated as fixed because replicate-level estimates or standard errors for person-years were not available. The primary analysis comprised 10,000 simulation iterations, while sensitivity analyses comprised 1,000 iterations each.

We parameterized our hypothetical *Shigella* vaccine based on the World Health Organization’s (WHO) Preferred Product Characteristics [6] and the profiles of candidates currently in the clinical pipeline [25] (Table 1). Vaccine efficacy (VE) against *Shigella*-attributed medically attended diarrhoea (MSD) was treated as an uncertain, severity-specific parameter. For each simulation iteration, VE against non-severe episodes was sampled from a beta distribution with shape parameters α = 6 and β = 4, corresponding to a mean VE of 60% [14], while VE against severe episodes was sampled from a beta distribution with shape parameters α = 7 and β = 3, corresponding to a mean VE of 70%. A single VE value was drawn per simulation iteration and applied to eligible episodes in that iteration. The primary vaccination schedule assumed administration of the first dose at 6 months and the second dose at 9 months of age. This schedule was selected to represent a hypothetical two-dose infant vaccination programme, consistent with the proposed target age and schedules considered in the Shigella vaccine literature [26]. Vaccine-induced protection was assumed to develop progressively following vaccination. Specifically, protection was assumed to begin 14 days after the first dose, at which point VE was set to 50% of the sampled Full VE. This partial protection was assumed to continue until 14 days after administration of the second dose, when the full sampled VE was applied [14]. Accordingly, an episode was eligible for direct protection if it occurred in a vaccinated child at least 14 days after the first dose; episodes occurring during this first-dose phase were assigned 50% of the relevant severity-specific VE, whereas episodes occurring at least 14 days after the second dose were assigned the full VE [27]. Vaccination status was assigned at the child level according to the specified vaccination coverage. The primary analysis assumed 100% coverage, while a lower-coverage scenario assumed 60% coverage.

**Table 1.** Simulated *Shigella* vaccination scenarios, including vaccination schedules, vaccine efficacy, coverage, indirect protection, and severity attenuation.

| **Scenario** | **Dosing schedule** | **Mean VE (Beta distribution)** | **VE during first-dose phase<sup>β</sup>** | **Full VE after second dose<sup>£</sup>** | **Vaccination coverage** | **Indirect protection\*** | **Severity attenuation** |
|---|---|---|---|---|---|---|---|
| Primary | First: 6 months; Second: 9 months | Non-severe: 60% (Beta(6, 4)); Severe: 70% (Beta(7, 3)) | 30% non-severe; 35% severe | 60% non-severe; 70% severe | 100% | 20% | 0% |
| Sensitivity 1: Reduced coverage | First: 6 months; Second: 9 months | Non-severe: 60% (Beta(6, 4)); Severe: 70% (Beta(7, 3)) | 30% non-severe; 35% severe | 60% non-severe; 70% severe | 60% | 20% | 0% |
| Sensitivity 2: Delayed schedule | First: 9 months; Second: 12 months | Non-severe: 60% (Beta(6, 4)); Severe: 70% (Beta(7, 3)) | 30% non-severe; 35% severe | 60% non-severe; 70% severe | 100% | 20% | 0% |
| Sensitivity 3: Further delayed schedule | First: 12 months; Second: 15 months | Non-severe: 60% (Beta(6, 4)); Severe: 70% (Beta(7, 3)) | 30% non-severe; 35% severe | 60% non-severe; 70% severe | 100% | 20% | 0% |
| Sensitivity 4: Lower VE | First: 6 months; Second: 9 months | Non-severe: 40% (Beta(4, 6)); Severe: 50% (Beta(5, 5)) | 20% non-severe; 25% severe | 40% non-severe; 50% severe | 100% | 20% | 0% |
| Sensitivity 5: Higher VE | First: 6 months; Second: 9 months | Non-severe: 80% (Beta(8, 2)); Severe: 90% (Beta(9, 1)) | 40% non-severe; 45% severe | 80% non-severe; 90% severe | 100% | 20% | 0% |
| Sensitivity 6: Severity attenuation | First: 6 months; Second: 9 months | Non-severe: 60% (Beta(6, 4)); Severe: 70% (Beta(7, 3)) | 30% non-severe; 35% severe | 60% non-severe; 70% severe | 100% | 20% | 20% |

*VE- Vaccine efficacy*
<sup>β</sup>*First-dose phase: protection begins 14 days after the first dose and continues until 14 days after the second dose. VE during this period is 50% of the full, severity-specific VE.*
<sup>£</sup>*Full VE onset**:** Full severity-specific VE applies from 14 days after the second dose.*
**\*-** *Indirect protection eligibility: Infants <6 months and unvaccinated children aged >=6 months*

Direct vaccine protection was applied only to *Shigella*-attributed MSD episodes occurring in vaccinated children after the assumed protection initiation date. For each eligible episode, prevention was simulated as a Bernoulli event using the vaccine efficacy sampled in that iteration, adjusted according to the number of doses received and the time elapsed since vaccination. Episodes not attributed to *Shigella* were not directly affected by vaccination. We additionally incorporated an assumed indirect protection effect of 20% among unvaccinated children in the vaccinated population consistent with a previous simulation study [14] and observations of indirect protection associated with the Vi-tetanus toxoid conjugate vaccine in Bangladesh [28]. This was implemented as a 20% probability of preventing a *Shigella*-attributed episode among children younger than 6 months, who were not yet eligible for vaccination, and unvaccinated children aged 6–59 months. This reflected the assumed population-level reduction in *Shigella* transmission resulting from vaccination. Indirect protection was applied separately from direct vaccine efficacy and was not applied to non-*Shigella* diarrheal episodes. Importantly, indirect protection was included in the primary analysis, which assumed 100% coverage among vaccine-eligible children, as well as in the lower-coverage sensitivity scenario. Under the primary coverage assumption, its contribution was therefore principally among infants younger than 6 months; under the 60% coverage scenario, it additionally applied to unvaccinated children aged 6–59 months.

In addition to preventing *Shigella*-attributed MSD episodes through severity-specific VE, we explored a separate potential vaccine effect on the severity of breakthrough episodes. Severity attenuation was restricted to severe *Shigella*-attributed MSD episodes occurring in vaccinated children after vaccine protection had commenced and that were not prevented by vaccination. Attenuation was simulated as a Bernoulli event using the specified attenuation probability. The primary analysis assumed no additional severity attenuation (0%). A sensitivity scenario assumed a 20% probability of attenuation [14]. Attenuated episodes remained *Shigella*-attributed but were no longer counted as severe in the severe-disease incidence endpoint. Thus, prevention and severity attenuation were modelled as separate mechanisms.

For each simulation iteration, we calculated incidence rates under the no-vaccination and vaccination scenarios using the same person-time denominator. The analysis considered all-cause diarrhea, *Shigella*-attributed MSD, and severe *Shigella*-attributed MSD. Absolute vaccine impact was expressed as the incidence rate difference (IRD), calculated as: [*IRD = IR_no vaccine - IR_vaccine*]. The IRD was expressed as episodes averted per 100 child-years, with positive values indicating a reduction in incidence following vaccination. Relative vaccine impact was expressed as the incidence rate ratio (IRR): [*IRR = IR_vaccine/IR_no vaccine*]. Relative reduction in incidence was calculated as: *[Relative reduction = 100 * (1-IRR)].* An IRR below 1 indicated a reduction in incidence associated with vaccination. These measures were calculated for the overall population, separately by site and age category, and for age categories pooled across sites. Simulation estimates were summarized using the median and the 2.5th and 97.5th percentiles of the iteration-specific estimates, representing the median estimate and 95% simulation interval (SI), respectively.

### Sensitivity Analyses

We evaluated the robustness of the estimated vaccine impact under alternative assumptions regarding vaccination coverage, vaccination schedules, vaccine efficacy, and severity attenuation. The scenarios included: i.) 60% coverage, compared with 100% in the primary analysis. ii.) alternative vaccination schedules, with the first and second doses at 9 and 12 months, and at 12 and 15 months, respectively [14]. iii.) lower and higher severity-specific VE assumptions, compared with the primary assumptions of mean VE of 60% against non-severe episodes and 70% against severe episodes. The lower-VE scenario assumed mean VE of 40% against non-severe episodes and 50% against severe episodes, represented by beta distributions with shape parameters α = 4, β = 6 and α = 5, β = 5, respectively. The higher-VE scenario assumed mean VE of 80% against non-severe episodes and 90% against severe episodes, represented by beta distributions with shape parameters α = 8, β = 2 and α = 9, β = 1, respectively; iv.) a 20% probability of attenuating severe breakthrough *Shigella* episodes, compared with 0% in the primary analysis. For all scenarios, the assumed 50% of full VE during the first-dose protection phase and full severity-specific VE from 14 days after the second dose were retained. The assumed indirect protection effect was maintained at 20% across scenarios. Incidence rates, IRDs, IRRs, and relative reductions were recalculated for each scenario.

### Modelling Potential Effects on Child Growth

We also evaluated the potential impact of preventing *Shigella*-attributed MSD episodes on subsequent linear growth. For each simulation iteration, a growth-effect parameter was sampled from a normal distribution centered on a mean effect of −0.03 LAZ/HAZ units per diarrheal episode, with an assumed 95% interval of −0.05 to 0.00 [29]. Sampling was restricted to negative values to reflect the assumption that diarrheal episodes adversely affect linear growth. The number of prevented *Shigella*-attributed episodes occurring before the child’s growth assessment date was calculated. The counterfactual length-for-age z-score/height-for-age Z-score (LAZ/HAZ) under vaccination was then estimated by adding the cumulative growth benefit associated with prevented episodes to the observed LAZ/HAZ under the no-vaccination scenario. Stunting was defined as LAZ/HAZ < −2. Mean HAZ and stunting prevalence were calculated under both scenarios, and differences between the vaccination and no-vaccination scenarios were summarized across simulation iterations.

All data preparation, simulations and statistical analyses were carried out using R software, version 4.6.0 (R Foundation for Statistical Computing, Vienna, Austria).

### Ethical Considerations

The protocol for the current study was reviewed and approved by the Scientific and Ethical Review Unit (SERU) of the Kenya Medical Research Institute (KEMRI) with the approval granted under KEMRI SERU#5416. Moreover, the primary studies (GEMS, VIDA and EFGH) received ethical approvals from the Institutional Review Boards (IRBs) of all participating institutions in Kenya, Mali and the Gambia. Prior to initiating any study procedures, written informed consent was obtained from each caregiver of all participating children across all three studies.

## Results

The analysis included children from GEMS (n=2,130), VIDA (n=4,276), and EFGH (n=1,274), of whom 23.3% (n=496), 25.7% (n=1,098), and 23.4% (n=298) had *Shigella* attributable MSD episodes, respectively. Among these *Shigella* cases, severe disease occurred in 6.2% (n=30) in GEMS, 26.9% (n=295) in VIDA, and 1.7% (n=5) in EFGH, while baseline stunting was observed in 25.6% (n=127), 25.0% (n=274), and 20.5% (n=61), respectively (Table 2).

**Table 2.** Distribution of diarrheal episodes, *Shigella*-attributed diarrhea, disease severity, and baseline stunting among children enrolled in GEMS, VIDA and EFGH by study and age group

| **Study** | **Age category** | **Diarrhea episodes** | ***Shigella* episodes** | **Severe *Shigella*** | **Non-severe *Shigella*** | **Baseline stunting** | ***Shigella* baseline stunting** |
|---|---|---|---|---|---|---|---|
| GEMS | 0-11 | 752 | 79 (10.5%) | 6 (7.6%) | 73 (92.4%) | 116 (15.4%) | 19 (24.1%) |
|  | 12-23 | 746 | 245 (32.8%) | 15 (6.1%) | 230 (93.9%) | 181 (24.3%) | 53 (21.6%) |
|  | 24-59 | 632 | 172 (27.2%) | 9 (5.2%) | 163 (94.8%) | 200 (31.7%) | 55 (32.0%) |
|  | Overall | 2130 | 496 (23.3%) | 30 (6.0%) | 466 (94.0%) | 497 (23.4%) | 127 (25.6%) |
| VIDA | 0-11 | 1561 | 172 (11.0%) | 64 (37.2%) | 108 (62.8%) | 238 (15.3%) | 33 (19.2%) |
|  | 12-23 | 1477 | 517 (35.0%) | 151 (29.2%) | 366 (70.8%) | 377 (25.6%) | 137 (26.5%) |
|  | 24-59 | 1238 | 409 (33.0%) | 80 (19.6%) | 329 (80.4%) | 319 (25.8%) | 104 (25.4%) |
|  | Overall | 4276 | 1098 (25.7%) | 295 (26.9%) | 803 (73.1%) | 934 (21.9%) | 274 (25.0%) |
| EFGH | 0-11 | 526 | 40 (7.6%) | 0 (0.0%) | 40 (100.0%) | 65 (12.4%) | 4 (10.0%) |
|  | 12-23 | 549 | 182 (33.2%) | 4 (2.2%) | 178 (97.8%) | 127 (23.2%) | 39 (21.4%) |
|  | 24-59 | 199 | 76 (38.2%) | 1 (1.3%) | 75 (98.7%) | 43 (21.6%) | 18 (23.7%) |
|  | Overall | 1274 | 298 (23.4%) | 5 (1.7%) | 293 (98.3%) | 235 (18.5%) | 61 (20.5%) |

GEMS- Global Enteric Multicenter Study; VIDA- Vaccine Impact on Diarrhea in Africa; EFGH - Enterics for Global Health Shigella Surveillance

### Overall vaccine impact on all-cause and Shigella-attributable diarrhea

In the simulated vaccine scenario, vaccination was associated with a reduction in both all-cause MSD and *Shigella*-attributable MSD incidence across all age groups. The overall all-cause MSD incidence decreased from 3.39 to 2.89 episodes per 100 child-years (Fig 1; Table 3), corresponding to an incidence rate difference (IRD) of 0.50 episodes per 100 child-years (95% SI: 0.29–0.67) and a relative reduction of 14.69% (95% SI: 8.70–19.88). The absolute reductions, IRD, varied by age, with the largest reductions observed among children aged 12– 23 months 1.09 per 100 child-years (95% SI: 0.65–1.49) compared to 0.33 (95% SI: 0.20–0.45) and 0.31 (95% SI: 0.18–0.43) among those aged 24–59 months and infants aged 0–11 months, respectively (Table 3).

**Fig 1.**
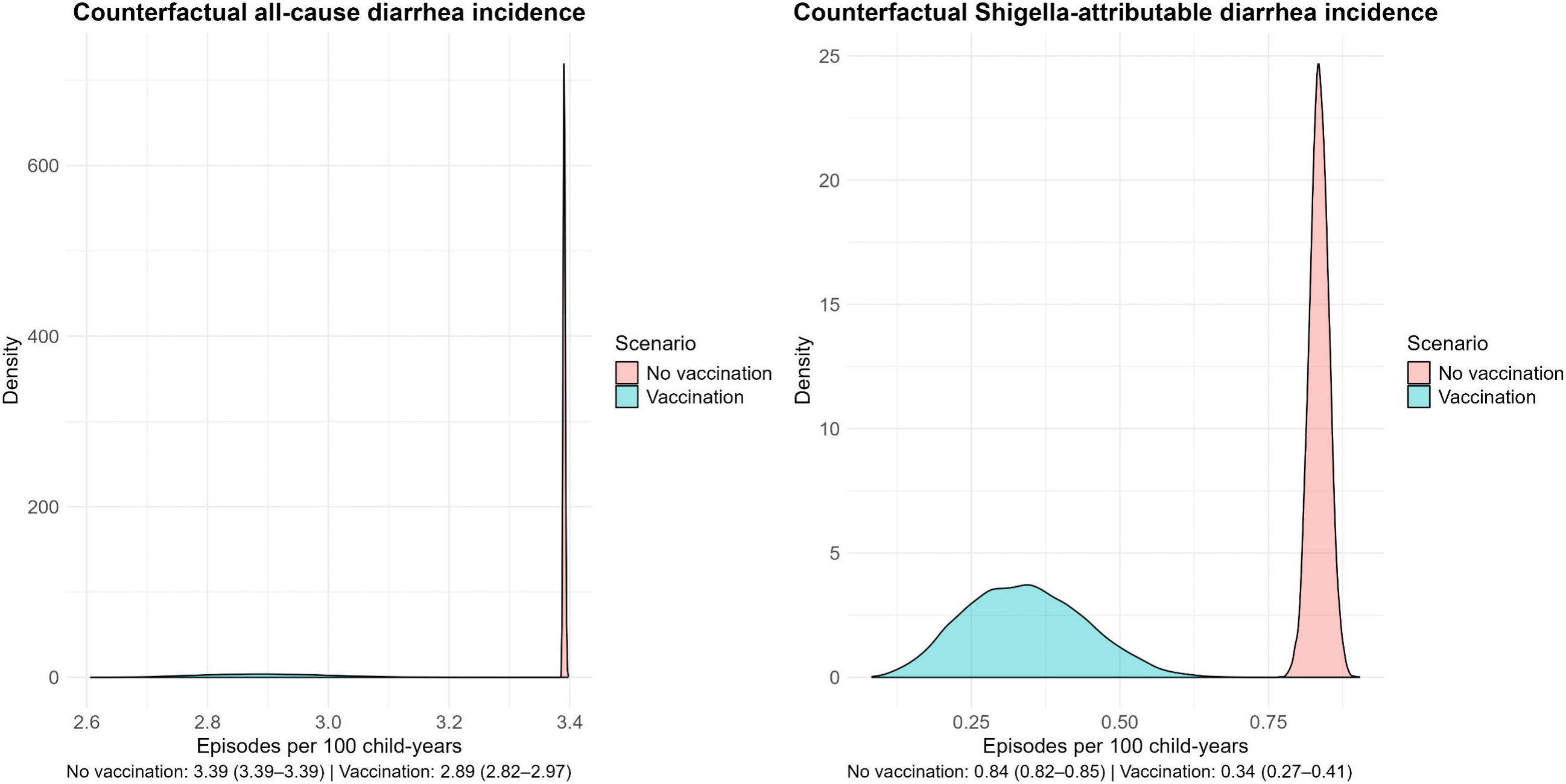
Distribution of simulated all-cause diarrhea incidence under no-vaccination and primary vaccination scenario among children aged 0–59 months.

**Table 3:** Estimated impact of a hypothetical two-dose *Shigella* vaccine on all-cause diarrhea, *Shigella*-attributable diarrhea, and severe *Shigella* diarrhea incidence among children aged 0– 59 months in the primary vaccination scenario

| **Characteristics** | **0-11 months** | **12-23 months** | **24-59 months** | **Overall** |
|  | **Estimate [95% CI]** | **Estimate [95% CI]** | **Estimate [95% CI]** | **Estimate [95% CI]** |
|---|---|---|---|---|
| Diarrhea rate no_vaccine | 6.95 [6.75-7.16] | 5.15 [5.00-5.30] | 1.57 [1.51-1.63] | 3.39 [3.39-3.39] |
| Diarrhea rate vaccine | 6.62 [6.40-6.86] | 4.06 [3.65-4.53] | 1.26 [1.14-1.41] | 2.89 [2.72-3.10] |
| Diarrhea IRD | 0.33 [0.20-0.45] | 1.09 [0.65-1.49] | 0.31 [0.18-0.43] | 0.50 [0.29-0.67] |
| Diarrhea IRR | 0.95 [0.94-0.97] | 0.79 [0.71-0.87] | 0.80 [0.73-0.89] | 0.85 [0.80-0.91] |
| Diarrhea relative reduction | 4.71 [2.88-6.42] | 21.22 [12.56-28.80] | 19.64 [11.12-27.04] | 14.69 [8.70-19.88] |
| *Shigella* rate no_vaccine | 0.71 [0.63-0.79] | 1.75 [1.65-1.86] | 0.50 [0.46-0.54] | 0.84 [0.80-0.87] |
| *Shigella* rate vaccine | 0.38 [0.27-0.52] | 0.66 [0.28-1.11] | 0.19 [0.08-0.32] | 0.34 [0.16-0.54] |
| *Shigella* IRD | 0.33 [0.20-0.45] | 1.09 [0.65-1.49] | 0.31 [0.18-0.43] | 0.50 [0.29-0.67] |
| *Shigella* IRR | 0.54 [0.38-0.72] | 0.38 [0.16-0.63] | 0.38 [0.15-0.65] | 0.40 [0.19-0.65] |
| *Shigella* relative reduction | 46.15 [28.36-61.51] | 62.25 [37.12-84.26] | 62.04 [35.28-84.56] | 59.62 [35.39-80.52] |
| Severe *Shigella* rate no_vaccine | 0.17 [0.13-0.21] | 0.32 [0.27-0.36] | 0.07 [0.05-0.08] | 0.15 [0.13-0.16] |
| Severe *Shigella* rate vaccine | 0.08 [0.05-0.13] | 0.09 [0.02-0.19] | 0.02 [0.00-0.04] | 0.05 [0.02-0.09] |
| Severe *Shigella* IRD | 0.09 [0.04-0.13] | 0.22 [0.12-0.30] | 0.05 [0.03-0.07] | 0.10 [0.05-0.13] |
| Severe *Shigella* IRR | 0.48 [0.28-0.73] | 0.29 [0.07-0.61] | 0.29 [0.06-0.62] | 0.33 [0.12-0.62] |
| Severe *Shigella* relative reduction | 52.17 [27.40-71.67] | 71.36 [39.34-93.08] | 71.43 [38.27-93.51] | 67.26 [37.54-87.61] |

IRR- Incidence Rate Ratio
IRD-Incidence Rate Difference

The impact was greater for *Shigella*-attributable diarrhea. Overall incidence of *Shigella*-attributable diarrhea decreased from 0.84 to 0.34 episodes per 100 child-years (Fig 1; Table 3), representing an IRD of 0.50 episodes per 100 child-years (95% SI: 0.29–0.67) and a relative reduction of 59.62% (95% SI: 35.39–80.52). Similar to all-cause MSD, we observed an age-specific pattern for absolute reductions, with the largest reduction among children aged 12–23 months (1.09 per 100 child-years [95% SI: 0.65–1.49]), followed by those aged 0–11 months (0.33 [95% SI: 0.20–0.45]) and 24–59 months (0.31 [95% SI: 0.18–0.43]) (Table 3).

A similar pattern was observed for severe *Shigella*-attributable diarrhea. Overall incidence decreased from 0.15 to 0.05 episodes per 100 child-years, corresponding to an IRD of 0.10 episodes per 100 child-years (95% SI: 0.08–0.11) and a relative reduction of 67.26% (95% SI: 37.54-87.61). The largest absolute reductions were observed among children aged 12–23 months (0.22 per 100 child-years [95% SI: 0.12–0.30]), followed by infants aged 0–11 months (0.09 [95% SI: 0.04–0.13]) and those aged 24–59 months (0.05 [95% SI: 0.03–0.07]) (Table 3).

### Site-specific vaccine impact on all-cause and Shigella-attributable diarrhea

At the site level, the vaccination scenario was associated with reductions in all-cause MSD incidence across all three countries. In Kenya, incidence declined from 4.12 to 3.66 episodes per 100 child-years, corresponding to an absolute reduction of 0.46 episodes per 100 child-years (95% SI: 0.29–0.62) and a relative reduction of 17.15% (95% SI: 9.96-14.99). In Mali, incidence decreased from 3.39 to 2.97 episodes per 100 child-years, an absolute reduction of 0.42 (95% SI: 0.23–0.60) and a relative reduction of 12.48% (95% SI: 6.70–17.66). The largest reduction was projected in The Gambia, where incidence declined from 2.80 to 2.21 episodes per 100 child-years, representing an absolute reduction of 0.59 (95% SI: 0.35–0.80) and a relative reduction of 21.10% (95% SI: 12.42–28.67) (Fig 2; Table 4).

**Fig 2.**
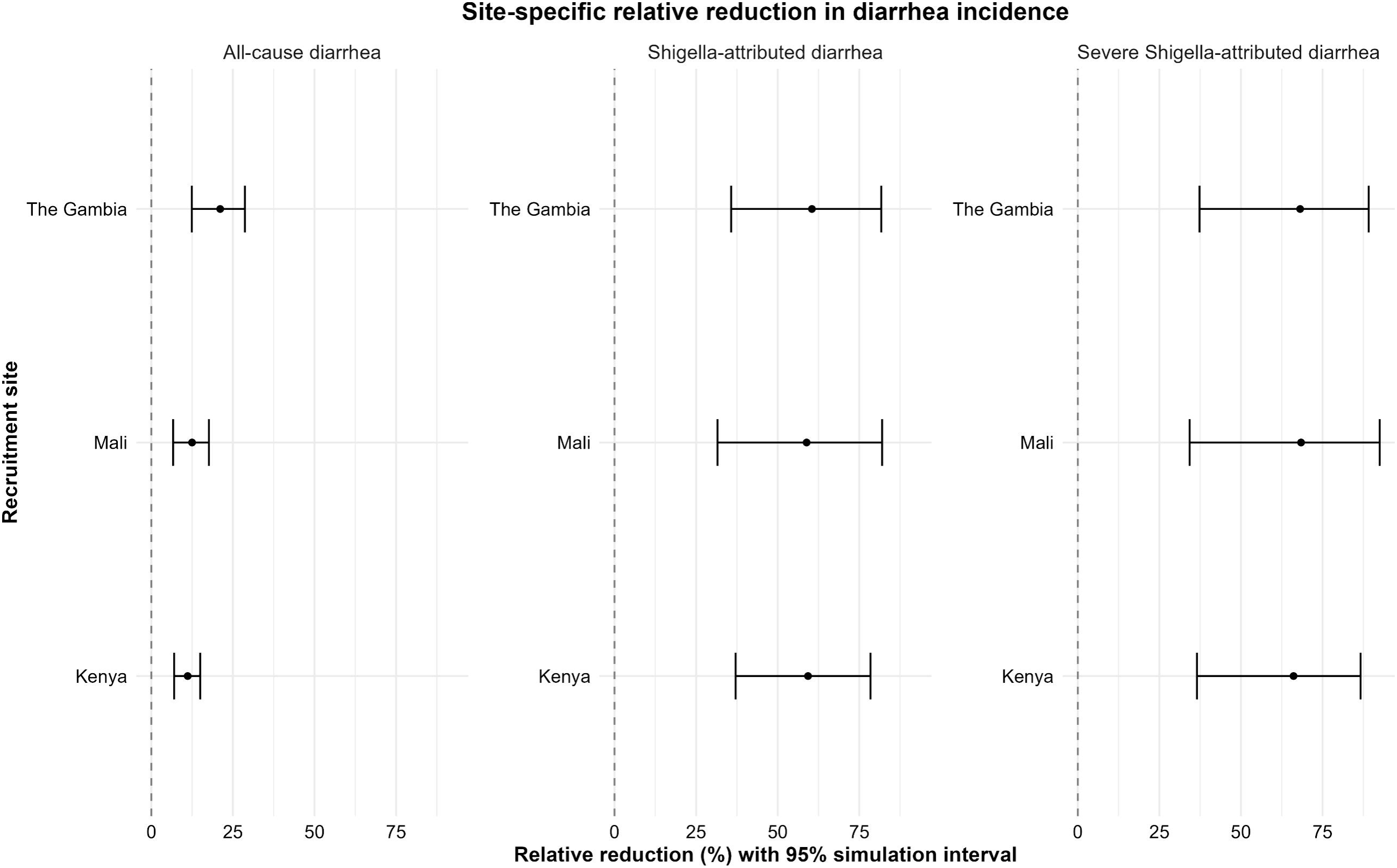
Site-specific relative reductions in all-cause, *Shigella*-attributable, and severe *Shigella*-attributable diarrhea incidence under primary vaccine scenario among children aged 0–59 months.

**Table 4.** Site-specific relative reductions in all-cause, *Shigella*-attributable, and severe *Shigella*-attributable diarrhea incidence among children aged 0–59 months.

| **Characteristics** | **Kenya** |  |  |  | **Mali** |  |  |  | **The Gambia** |  |  |  |
|  | **0-11 months** | **12-23 months** | **24-59 months** | **Overall** | **0-11 months** | **12-23 months** | **24-59 months** | **Overall** | **0-11 months** | **12-23 months** | **24-59 months** | **Overall** |
|  | **Estimate [95% CI]** | **Estimate [95% CI]** | **Estimate [95% CI]** | **Estimate [95% CI]** | **Estimate [95% CI]** | **Estimate [95% CI]** | **Estimate [95% CI]** | **Estimate [95% CI]** | **Estimate [95% CI]** | **Estimate [95% CI]** | **Estimate [95% CI]** | **Estimate [95% CI]** |
|---|---|---|---|---|---|---|---|---|---|---|---|---|
| Diarrhea rate no_vaccine | 9.08 [8.67-9.49] | 5.48 [5.20-5.76] | 1.92 [1.80-2.04] | 4.12 [4.12-4.13] | 6.28 [5.96-6.59] | 5.01 [4.75-5.28] | 1.67 [1.56-1.78] | 3.39 [3.38-3.39] | 5.77 [5.45-6.10] | 4.97 [4.71-5.22] | 1.23 [1.15-1.32] | 2.80 [2.80-2.81] |
| Diarrhea rate vaccine | 8.79 [8.37-9.22] | 4.61 [4.22-5.02] | 1.59 [1.43-1.76] | 3.66 [3.50-3.83] | 6.06 [5.73-6.39] | 4.03 [3.58-4.56] | 1.41 [1.26-1.57] | 2.97 [2.79-3.16] | 5.29 [4.94-5.65] | 3.57 [3.03-4.18] | 0.90 [0.77-1.06] | 2.21 [2.00-2.46] |
| Diarrhea IRD | 0.28 [0.16-0.41] | 0.87 [0.55-1.19] | 0.33 [0.19-0.46] | 0.46 [0.29-0.62] | 0.22 [0.12-0.34] | 0.98 [0.51-1.41] | 0.26 [0.13-0.38] | 0.42 [0.23-0.60] | 0.47 [0.28-0.68] | 1.40 [0.82-1.92] | 0.33 [0.19-0.46] | 0.59 [0.35-0.80] |
| Diarrhea IRR | 0.97 [0.95-0.98] | 0.84 [0.78-0.90] | 0.83 [0.76-0.90] | 0.89 [0.85-0.93] | 0.96 [0.95-0.98] | 0.80 [0.72-0.90] | 0.85 [0.77-0.92] | 0.88 [0.82-0.93] | 0.92 [0.88-0.95] | 0.72 [0.61-0.84] | 0.73 [0.63-0.85] | 0.79 [0.71-0.88] |
| Diarrhea relative reduction | 3.07 [1.75-4.57] | 15.83 [10.02-21.57] | 17.15 [9.96-23.78] | 11.15 [6.98-14.99] | 3.53 [1.83-5.40] | 19.54 [10.23-27.89] | 15.49 [7.85-22.54] | 12.48 [6.70-17.66] | 8.21 [4.82-11.68] | 28.19 [16.47-38.54] | 26.69 [15.09-37.07] | 21.10 [12.42-28.67] |
| *Shigella* rate no_vaccine | 0.70[0.56-0.85] | 1.37 [1.21-1.54] | 0.53 [0.46-0.60] | 0.78 [0.72-0.84] | 0.51 [0.40-0.63] | 1.60 [1.42-1.78] | 0.43 [0.36-0.49] | 0.72 [0.67-0.78] | 0.93 [0.78-1.09] | 2.25 [2.06-2.44] | 0.53 [0.47-0.59] | 0.98 [0.93-1.03] |
| *Shigella* rate vaccine | 0.42 [0.28-0.57] | 0.50 [0.22-0.83] | 0.20 [0.08-0.34] | 0.32 [0.16-0.49] | 0.28 [0.17-0.42] | 0.61 [0.23-1.10] | 0.16 [0.06-0.30] | 0.30 [0.13-0.50] | 0.45 [0.27-0.67] | 0.85 [0.35-1.43] | 0.20 [0.08-0.35] | 0.39 [0.18-0.63] |
| *Shigella* IRD | 0.28 [0.16-0.41] | 0.87 [0.55-1.19] | 0.33 [0.19-0.46] | 0.46 [0.29-0.62] | 0.22 [0.12-0.34] | 0.98 [0.51-1.41] | 0.26 [0.13-0.38] | 0.42 [0.23-0.60] | 0.47 [0.28-0.68] | 1.40 [0.82-1.92] | 0.33 [0.19-0.46] | 0.59 [0.35-0.80] |
| *Shigella* IRR | 0.60[0.44-0.76] | 0.37 [0.16-0.60] | 0.38 [0.16-0.63] | 0.41 [0.22-0.63] | 0.56 [0.37-0.76] | 0.39 [0.14-0.68] | 0.39 [0.14-0.69] | 0.41 [0.18-0.68] | 0.49 [0.31-0.69] | 0.38 [0.16-0.63] | 0.38 [0.15-0.65] | 0.40 [0.18-0.64] |
| *Shigella* relative reduction | 40.00 [23.60-56.18] | 63.46 [40.36-83.78] | 62.44 [36.70-84.24] | 59.29 [37.08-78.43] | 44.05 [23.61-63.16] | 61.36 [32.23-85.77] | 61.15 [31.25-86.23] | 58.85 [31.54-82.00] | 51.20 [30.58-69.47] | 62.30 [36.56-84.32] | 62.20 [35.06-84.90] | 60.48 [35.72-81.73] |
| Severe *Shigella* rate no_vaccine | 0.20 [0.13-0.28] | 0.42 [0.33-0.52] | 0.10 [0.07-0.14] | 0.20 [0.17-0.24] | 0.08 [0.03-0.12] | 0.11 [0.06-0.16] | 0.02 [0.01-0.04] | 0.06 [0.04-0.07] | 0.24 [0.17-0.33] | 0.40 [0.32-0.49] | 0.08 [0.05-0.10] | 0.18 [0.15-0.20] |
| Severe *Shigella* rate vaccine | 0.11 [0.06-0.19] | 0.12 [0.02-0.27] | 0.03 [0.01-0.07] | 0.07 [0.03-0.13] | 0.03 [0.01-0.07] | 0.03 [0.00-0.08] | 0.01 [0.00-0.02] | 0.02 [0.00-0.04] | 0.10 [0.04-0.19] | 0.11 [0.03-0.25] | 0.02 [0.00-0.05] | 0.06 [0.02-0.11] |
| Severe *Shigella* IRD | 0.08 [0.03-0.15] | 0.30 [0.16-0.43] | 0.07 [0.04-0.11] | 0.13 [0.07-0.18] | 0.04 [0.01-0.09] | 0.08 [0.03-0.13] | 0.02 [0.00-0.03] | 0.04 [0.02-0.06] | 0.14 [0.06-0.22] | 0.28 [0.15-0.41] | 0.05 [0.02-0.08] | 0.12 [0.06-0.16] |
| Severe *Shigella* IRR | 0.59 [0.35-0.83] | 0.28 [0.06-0.62] | 0.29 [0.05-0.64] | 0.34 [0.13-0.63] | 0.38 [0.06-0.80] | 0.29 [0.00-0.68] | 0.29 [0.00-0.75] | 0.32 [0.07-0.66] | 0.43 [0.19-0.72] | 0.29 [0.06-0.62] | 0.28 [0.05-0.64] | 0.32 [0.11-0.63] |
| Severe *Shigella* relative reduction | 40.91 [16.6-65.22] | 71.62 [38.09-94.12] | 71.43 [36.00-94.87] | 66.12 [36.54-86.67] | 61.54 [20.00-93.75] | 71.43 [31.58-100.00] | 71.43 [25.00-100.00] | 68.42 [34.29-92.50] | 57.14 [27.59-80.77] | 71.43 [38.10-93.69] | 71.77 [35.90-95.24] | 68.13 [37.32-89.13] |

For *Shigella*-attributable diarrhea, the projected relative reductions were similar across sites: 59.20% (95% SI: 37.08–78.43) in Kenya, 58.85% (95% SI: 31.54–82.00) in Mali, and 60.48% (95% SI: 35.72-81.73) in The Gambia. Corresponding incidence rates declined from 0.78 to 0.32, 0.72 to 0.30, and 0.98 to 0.39 episodes per 100 child-years, respectively. The supplied estimates indicate absolute reductions of 0.46 (95% SI: 0.29–0.62), 0.42 (95% SI: 0.23–0.60), and 0.59 (95% SI: 0.35–0.80) episodes per 100 child-years, respectively. Similarly, severe *Shigella*-attributable diarrhea declined across all sites, with relative reductions of 66.12% (95% SI: 36.54-86.67) in Kenya, 56.10% (95% SI: 23.81–83.78) in Mali, and 68.42% (95% SI: 34.29– 92.50) in The Gambia. The corresponding absolute reductions were 0.13 (95% SI: 0.07–0.18), 0.04 (95% SI: 0.02–0.06), and 0.12 (95% SI: 0.06–0.16) episodes per 100 child-years, respectively (Fig 2; Table 4).

### Vaccine impact on stunting and HAZ

The simulated vaccination scenario had no impact on mean HAZ, which remained at −1.33 under no vaccine scenario and -1.32 under primary vaccination scenario. The estimated mean difference was 0.00 (95% SI: 0.00–0.01). The mean HAZ difference distribution is concentrated slightly above zero, this is consistent with the summary estimate of 0.00 (95% simulation interval: 0.00–0.01), with no effect observed (Fig 3; Table 5).

**Fig 3.**
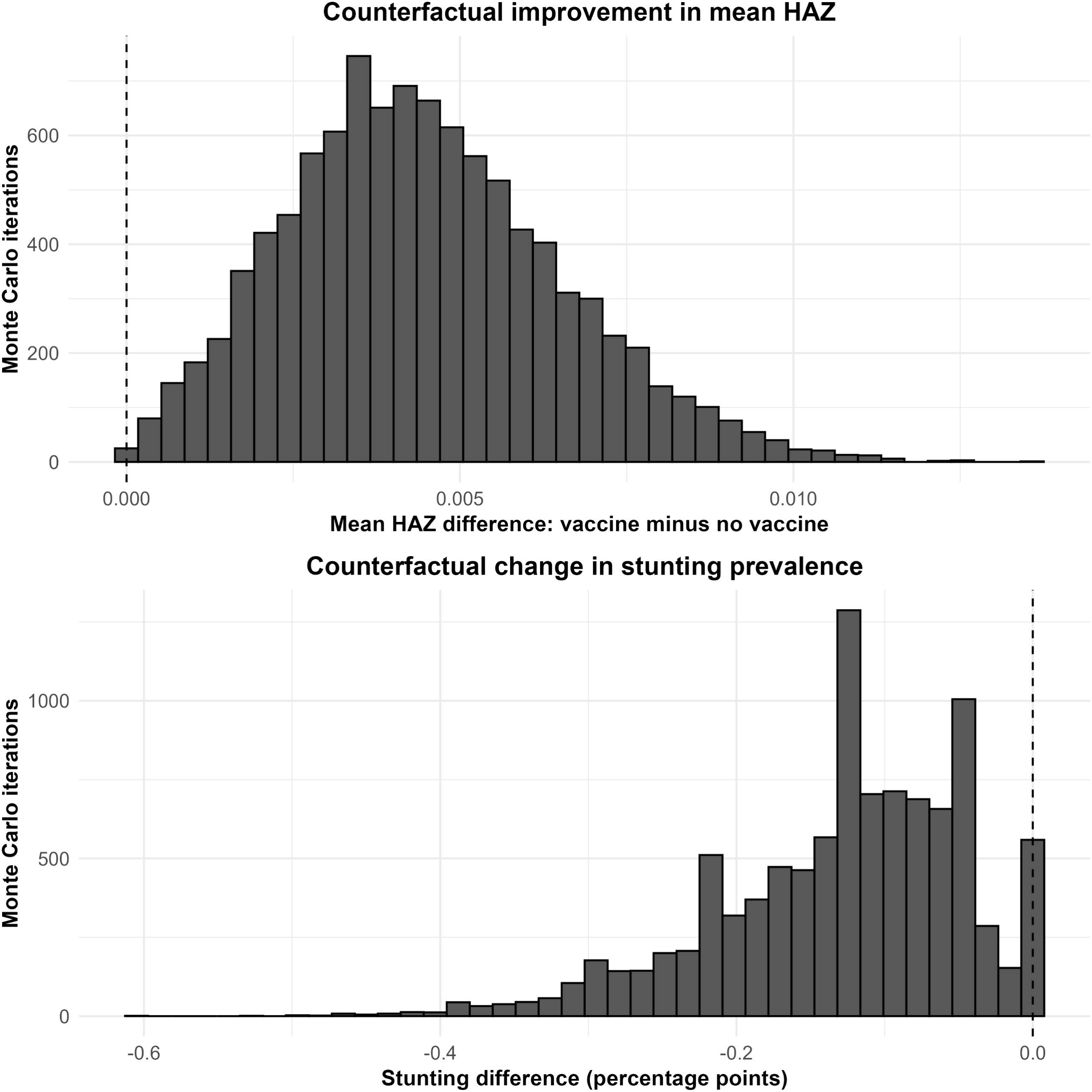
Distribution of simulated differences in mean height-for-age Z-score (HAZ) and stunting prevalence between the primary vaccination and no-vaccination scenarios across Monte Carlo iterations.

**Table 5.** Simulated impact of *Shigella* vaccination on mean height-for-age Z-score (HAZ) and stunting prevalence among children 0-59 months in the primary vaccination scenario

| **Characteristics** | **Mean HAZ** | **Stunting Prevalence** |
|  | **Estimate [95% CI]** | **Estimate [95% CI]** |
|---|---|---|
| No_vaccine scenario | -1.33 [-1.36--1.30] | 26.17 [25.20-27.17] |
| Vaccine scenario | -1.32 [-1.35--1.30] | 26.04 [25.06-27.05] |
| Difference | 0.00 [0.00-0.01] | -0.12 [-0.33-0.00] |
| Mean prevented episodes per child | - | 0.15 [0.09-0.20] |

In contrast, stunting prevalence decreased slightly from 26.197 (95% SI: 25.20–27.17) under the no-vaccine scenario to 26.04 (25.06–27.05) under vaccination, corresponding to an absolute reduction of 0.12 percentage points (95% SI: −0.33–0.00). The estimated mean number of stunting cases prevented was 0.15 per child (95% SI: 0.09–0.20) (Table 5). Similarly, the stunting difference distribution is predominantly below zero, indicating lower stunting prevalence under vaccination. The distribution is concentrated toward reductions of approximately 0.09– 0.20 percentage points, with some iterations showing larger reductions. This agrees with the estimated absolute difference of −0.12 percentage points (Fig 3).

### Sensitivity Analyses

Overall, vaccine impact was most sensitive to assumptions about VE, coverage, and vaccination timing, whereas growth outcomes showed minimal variation across scenarios. More specifically, the sensitivity analyses showed that vaccination consistently reduced MSD incidence, although the magnitude varied across assumptions. Compared with the primary analysis (0.50 per 100 child-years reduction; 95% SI: 0.29–0.67), absolute reductions per 100 child-years in all-cause MSD were smaller with 60% coverage (0.37), vaccination at 9–12 months (0.45) or 12–15 months (0.40), and 40% VE (0.33). Conversely, 80% VE increased the reduction to 0.66 per 100 child years, while 20% attenuation produced a similar estimate to the primary analysis (0.50) (Table 6). We observed similar reductions for *Shigella*-attributable MSD. Similar patterns were observed for severe *Shigella*-attributable MSD: the primary estimated absolute reduction was 0.10 per 100 child-years (95% SI: 27.97–81.63). This decreased to 0.07 with 60% coverage, 0.09 and 0.07 with the delayed vaccination schedules, and 0.07 with 40% VE. Increasing VE to 80% raised the reduction to 0.13 per 100 child-years, while 20% attenuation yielded a comparable reduction (0.11) (Table 6).

**Table 6.** Sensitivity analysis of the simulated impact of *Shigella* vaccination under alternative assumptions of vaccine coverage, vaccination timing, vaccine efficacy, and waning protection.

| **Characteristics** | **Primary** | **60% Coverage** | **Schedule 9-12 months** | **Schedule 12-15 months** | **40% VE** | **80% VE** | **20% Attenuation** |
|  | **Estimate [95% CI]** | **Estimate [95% CI]** | **Estimate [95% CI]** | **Estimate [95% CI]** | **Estimate [95% CI]** | **Estimate [95% CI]** | **Estimate [95% CI]** |
|---|---|---|---|---|---|---|---|
| Diarrhea rate no_vaccine | 3.39 [3.39-3.39] | 3.39 [3.39-3.39] | 3.39 [3.39-3.39] | 3.39 [3.39-3.39] | 3.39 [3.39-3.39] | 3.39 [3.39-3.39] | 3.39 [3.39-3.39] |
| Diarrhea rate vaccine | 2.89 [2.72-3.10] | 3.02 [2.92-3.15] | 2.94 [2.76-3.12] | 2.99 [2.85-3.15] | 3.06 [2.85-3.23] | 2.73 [2.61-2.91] | 2.89 [2.72-3.11] |
| Diarrhea IRD | 0.50 [0.29-0.67] | 0.37 [0.24-0.47] | 0.45 [0.27-0.63] | 0.40 [0.24-0.54] | 0.33 [0.17-0.54] | 0.6 6 [0.48-0.78] | 0.50 [0.28-0.68] |
| Diarrhea IRR | 0.85 [0.80-0.91] | 0.89 [0.86-0.93] | 0.87 [0.81-0.92] | 0.88 [0.84-0.93] | 0.90 [0.84-0.95] | 0.80 [0.77-0.86] | 0.85 [0.80-0.92] |
| Diarrhea relative reduction | 14.69 [8.70-19.88] | 10.98 [7.13-13.93] | 13.39 [7.94-18.53] | 11.70 [7.15-16.03] | 9.63 [4.87-15.84] | 19.53 [14.06-22.91] | 14.69 [8.70-19.88] |
| *Shigella* rate no_vaccine | 0.84 [0.80-0.87] | 0.84 [0.81-0.86] | 0.84 [0.80-0.87] | 0.84 [0.80-0.87] | 0.84 [0.80-0.87] | 0.84 [0.80-0.87] | 0.83 [0.80-0.87] |
| *Shigella* rate vaccine | 0.34 [0.16-0.54] | 0.46 [0.36-0.60] | 0.38 [0.21-0.56] | 0.44 [0.29-0.59] | 0.51 [0.30-0.68] | 0.17 [0.06-0.36] | 0.33 [0.15-0.56] |
| *Shigella* IRD | 0.50 [0.29-0.67] | 0.37 [0.24-0.47] | 0.45 [0.27-0.63] | 0.40 [0.24-0.54] | 0.33 [0.17-0.54] | 0.66 [0.48-0.78] | 0.50 [0.28-0.68] |
| *Shigella* IRR | 0.40 [0.19-0.65] | 0.56 [0.44-0.71] | 0.46 [0.26-0.68] | 0.52 [0.35-0.71] | 0.61 [0.36-0.81] | 0.21 [0.07-0.43] | 0.40 [0.19-0.67] |
| *Shigella* relative reduction | 59.62 [35.39-80.52] | 44.37 [28.83-56.18] | 54.28 [32.49-74.40] | 47.65 [28.84-65.25] | 39.00 [19.49-64.38] | 79.47 [57.00-92.50] | 60.03 [33.35-81.20] |
| Severe *Shigella* rate no_vaccine | 0.15 [0.13-0.16] | 0.15 [0.13-0.16] | 0.15 [0.13-0.16] | 0.15 [0.13-0.16] | 0.15 [0.13-0.16] | 0.15 [0.13-0.16] | 0.15 [0.13-0.16] |
| Severe *Shigella* rate vaccine | 0.05 [0.02-0.09] | 0.08 [0.06-0.11] | 0.06 [0.03-0.10] | 0.07 [0.05-0.11] | 0.08 [0.04-0.12] | 0.02 [0.01-0.05] | 0.04 [0.01-0.07] |
| Severe *Shigella* IRD | 0.10 [0.05-0.13] | 0.07 [0.04-0.09] | 0.09 [0.05-0.12] | 0.07 [0.04-0.10] | 0.07 [0.03-0.11] | 0.13 [0.09-0.15] | 0.11 [0.07-0.13] |
| Severe *Shigella* IRR | 0.33 [0.12-0.62] | 0.52 [0.39-0.71] | 0.39 [0.22-0.65] | 0.50 [0.35-0.72] | 0.51 [0.24-0.79] | 0.13 [0.05-0.37] | 0.27 [0.10-0.50] |
| Severe *Shigella* relative reduction | 67.26 [37.54-87.61] | 48.16 [29.27-60.97] | 61.00 [35.21-78.21] | 49.55 [27.72-65.38] | 48.69 [21.26-75.64] | 87.48 [63.47-94.72] | 73.40 [49.85-90.16] |
| Mean haz difference | 0.00 [0.00-0.01] | 0.00 [0.00-0.01] | 0.00 [0.00-0.01] | 0.00 [0.00-0.01] | 0.00 [0.00-0.01] | 0.01 [0.00-0.01] | 0.00 [0.00-0.01] |
| Stunting difference pp | -0.12 [-0.33-0.00] | -0.08 [-0.25-0.00] | -0.11 [-0.29-0.00] | -0.08 [-0.26-0.00] | -0.08 [-0.24-0.00] | -0.16 [-0.39-0.00] | -0.12 [-0.33-0.00] |

Growth outcomes remained unchanged across scenarios. Mean HAZ differences were approximately 0.00 (95% SI: 0.00–0.01), while reductions in stunting prevalence ranged from 0.08 percentage points under 40% VE to 0.16 under 80% VE, compared with 0.12 in the primary analysis (Table 6).

## Discussion

In this multi-cohort counterfactual simulation, we translated candidate vaccine attributes and longitudinal cohort data into population-level projections of *Shigella* vaccine impact on all-cause MSD, *Shigella*-attributable MSD, severe *Shigella*-attributable MSD and child growth outcomes among children under five across Kenya, Mali, and The Gambia. Overall, our findings indicate that *Shigella* immunization could substantially reduce *Shigella*-attributable MSD and severe diarrheal morbidity, alongside modest reductions in all-cause diarrhea. While proportional effectiveness against *Shigella* MSD was consistent across all three countries, absolute averted caseloads varied according to local baseline epidemiology. More specifically, the largest absolute reductions in all-cause and *Shigella*-attributable MSD were projected in The Gambia, whereas reductions in severe *Shigella*-attributable MSD were greatest in Kenya. Across settings, the greatest absolute benefits concentrated in the second year of life (12–23 months), mirroring the natural peak of *Shigella* incidence following the waning of maternal immunity and increased environmental exposure. Conversely, preventing acute *Shigella* MSD episodes produced negligible short-term shifts in mean height-for-age z-scores or stunting prevalence, suggesting that prevention of acute MSD episodes alone is insufficient to meaningfully alter population-level growth outcomes given the multifactorial etiology of linear growth faltering. Finally, sensitivity analyses demonstrated that realizing these projected population gains depends heavily on achieving high biological efficacy alongside timely, high-coverage delivery. Together, our findings provide an empirical foundation and highlight the importance of considering both absolute and relative disease reductions, alongside age-specific burden and program implementation factors, when assessing the potential public health value and informing the introduction of *Shigella* vaccines in high-burden settings.

The projected reductions in *Shigella*-attributable MSD, alongside additional benefits for all-cause diarrhea, are consistent with the pathogen-specific nature of vaccine protection and previous modelling evidence. The MAL-ED cohort-based simulation estimated that a two-dose vaccine with a mean 60% efficacy against severe disease administered at months 9 and 12 could reduce *Shigella*-attributable diarrhea of any severity by 34.5%, compared with 3.8% for all-cause diarrhea [14]. The sizable reduction in all-cause MSD, although not directly targeted by the vaccine, reflects the indirect impact of preventing *Shigella*-attributed episodes, given that *Shigella* is a leading etiological agent of MSD. Broader modelling across 102 low- and middle-income countries has also projected substantial reductions in *Shigella*-attributable disease and mortality, particularly in high-burden regions, reinforcing the potential public health value of vaccination [13]. These findings support continued investment in *Shigella* vaccine development and country-specific assessments of vaccine introduction. Such assessments should consider local disease burden, age-specific incidence, vaccine efficacy, achievable coverage, and delivery costs to estimate the potential health gains and inform economic evaluations. Beyond preventing MSD episodes, vaccination could potentially reduce severity of breakthrough *Shigella* episodes, healthcare utilization, and empiric antibiotic prescribing, although these benefits were not directly quantified in our study. For National Immunization Technical Advisory Groups (NITAGs), ministries of health, and global financing partners, including GAVI, combining relative vaccine impact with absolute disease reductions will be essential for evaluating affordability, prioritizing high-burden populations, and determining the potential value of integrating *Shigella* vaccination into routine childhood immunization programs.

Although relative reductions in *Shigella*-attributable MSD were broadly consistent across Kenya, Mali, and The Gambia, the largest absolute reductions in both *Shigella*-attributable and all-cause MSD were projected in The Gambia. These findings align closely with multi-site surveillance from the VIDA study, which established *Shigella* as a leading etiology across all three countries while documenting substantial geographic heterogeneity, including a higher overall *Shigella* attributable fraction in The Gambia and distinct site-level severity profiles [30]. Importantly, the uniformity of projected relative reductions reflects standardized counterfactual efficacy assumptions rather than proven equivalent biological immunogenicity across diverse transmission settings, where local *Shigella* serotype distributions, co-infections, and enteropathy may modulate real-world effectiveness. Furthermore, the divergence between overall episode reductions and severe disease reductions, highest in The Gambia and Kenya, respectively, illustrates how local baseline epidemiology, and case-severity distributions govern clinical outcomes even when proportional protection is constant. From a policy and financing perspective, these findings support the need for country-specific investment cases that involve economic evaluations and budget-impact assessments that account for local disease burden, alongside targeted prioritization of high-incidence countries and subnational hotspots to maximize absolute health gains and cost-effectiveness. Strengthening local surveillance to monitor disease burden and circulating serotypes will further inform high-yield vaccine introduction strategies.

The greater projected reductions among children aged 12–23 months, are consistent with epidemiological evidence from MAL-ED, GEMS, and VIDA identifying the second year of life as a period of substantial *Shigella* disease burden [30–32]. Mechanistically, this shift reflects the convergence of waning transplacental maternal antibodies, cessation of exclusive breastfeeding, and heightened environmental fecal-oral exposure as infants begin crawling, walking, and consuming complementary foods [31,33–35]. However, the projected age-specific impact also depends on baseline incidence and the timing and coverage of vaccination and should not be interpreted as evidence of greater biological vaccine efficacy in older children. These findings highlight the importance of delivering protection before or during the period of increasing disease burden. This is consistent with WHO preferred product characteristics, which identify children from 6 months of age, particularly those up to 36 months, as the primary target population. Aligning vaccination schedules with local age-specific epidemiology will therefore be important to maximize the potential impact of vaccine introduction.

Despite the potential reduction in diarrheal disease, vaccination was projected to have no short-term effects on HAZ and stunting prevalence. This finding is consistent with emerging evidence that pathogen-specific enteric vaccines may have limited measurable effects on population-level growth [11]. Codi et al. also demonstrated that growth benefits may be diluted across whole trial populations because only a subset of children experience shigellosis [11]. Several mechanisms may explain this limited impact. Candidate *Shigella* vaccines are unlikely to prevent asymptomatic colonization, while environmental enteric dysfunction, co-infections, gut dysbiosis, and nutritional deficiencies may continue to impair growth despite preventing symptomatic *Shigella* episodes [10]. Moreover, the contribution of different enteropathogens to growth faltering may be interdependent rather than simply additive [36]. These findings suggest that the absence of measurable short-term anthropometric benefits does not diminish the potential of vaccination to prevent acute *Shigella* morbidity; rather, it highlights the multifactorial and chronic nature of linear growth faltering and the likely need for sustained infection prevention alongside broader nutritional and environmental interventions. However, longitudinal studies have linked *Shigella* infection with subsequent growth faltering [32,37], thus, the potential contribution of *Shigella* vaccination to improving child growth warrants evaluation over longer follow-up periods. Consequently, *Shigella* vaccine investment cases may need to be anchored primarily on averted acute morbidity, severe diarrhea, hospitalizations, and antibiotic use rather than standalone short-term stunting reversal.

Sensitivity analyses highlight that the population-level impact of *Shigella* vaccination will depend on both vaccine performance and program implementation. Increasing vaccine efficacy substantially enhanced the projected reduction in *Shigella*-attributable MSD, whereas lower efficacy, reduced coverage, and delayed vaccination attenuated the benefits. These steep gradients align with broader enteric vaccine modeling and post-introduction rotavirus evaluations in sub-Saharan Africa [38,39], which show that suboptimal field immunogenicity or missed immunization touchpoints substantially erode morbidity reductions. Critically, clinical trial efficacy frequently diverges from programmatic effectiveness in high-burden settings. Environmental enteric dysfunction, maternal antibody interference, and malnutrition can dampen vaccine take [38], while incomplete serotype breadth against locally circulating *Shigella* strains [40] risks pushing real-world protection toward the lower bound of our sensitivity range. Simultaneously, supply-chain disruptions or delayed care-seeking can shift dosing past the critical pre-toddler window [41,42], leaving children vulnerable during peak exposure at 12–23 months. These findings highlight the need for developers and funders to prioritize multivalent candidates delivering robust, durable cross-serotype protection over lower-efficacy formulations. Additionally, Expanded Programme on Immunization (EPI) managers and ministries of health should monitor age-appropriate, on-time dosing, not merely cumulative coverage, by integrating *Shigella* vaccines into established 9-to-12-month routine visits. These findings show that biological efficacy alone does not determine public health impact; timely delivery and high, equitable coverage are equally important for translating individual-level protection into population-level disease reductions. Furthermore, evaluations of vaccine introduction should consider realistic implementation scenarios, including potential variation in coverage and efficacy, to provide robust estimates of health benefits, affordability, and cost-effectiveness across settings.

Several limitations should be considered when interpreting these findings. First, pooling GEMS, VIDA, and EFGH introduces heterogeneity across study periods, during which diarrheal epidemiology, healthcare-seeking behavior, and background interventions, may have changed. Second, person-time denominators were held constant across bootstrap iterations because replicate-level uncertainty estimates were unavailable, potentially narrowing the 95% simulation intervals for incidence rates and rate differences. Third, the primary analysis also assumed 100% coverage, representing an idealized upper bound rather than routine program performance. Finally, indirect protection was represented by a fixed 20% effect among unvaccinated children rather than a dynamic transmission model capturing changes in transmission, contact patterns, and coverage-dependent herd effects.

## Conclusion

*Shigella* vaccination has the potential to substantially reduce *Shigella*-attributable and severe MSD among children under five in high-burden sub-Saharan African settings, while delivering secondary reductions in overall diarrheal morbidity. By quantifying both relative effectiveness and absolute incidence reductions across Kenya, Mali, and The Gambia, this multi-cohort counterfactual simulation demonstrates that although proportional protection may be consistent across regions, real-world clinical gains are governed by local baseline incidence, severity profiles, and age-specific epidemiology, with the greatest burden averted in the second year of life. In contrast, preventing acute *Shigella* MSD episodes alone is unlikely to yield measurable short-term improvements in population-level linear growth, indicating that vaccine investment cases should be anchored primarily on averted acute morbidity, severe illness, healthcare utilization, and antibiotic use, while pairing immunization with other pertinent interventions. Although these projections are conditional on vaccine and implementation assumptions, they provide evidence to support continued investment in *Shigella* vaccine development and country-specific introduction assessments. Ultimately, translating candidate *Shigella* vaccines into lasting public health impact will require advancing high-efficacy, multivalent formulations alongside timely, high-coverage delivery aligned with peak early-childhood susceptibility.

## Acknowledgements

We extend our sincere gratitude to the study participants and their families across all sites for their willingness to participate in the three studies. We also thank the study staff in Kenya, Mali and The Gambia for their dedication and hard work, which made this research possible. We are further grateful to the physicians, administrators, and Ministry of Health officials at recruitment sites in each participating country for providing facilities, operational support, and the institutional permissions that enabled successful study implementation.

The findings and conclusions presented in this report are those of the authors and do not necessarily represent the official positions of the Kenya Medical Research Institute or the partnering institutions.

## Data Availability

The GEMS and VIDA datasets are publicly available on ClinEpiDB (https://clinepidb.org/ce/app) while the EFGH data is publicly available through the Vivli data-sharing platform (https://search.vivli.org/doiLanding/studies/PR00011860/isLanding).

## References

1. Khalil IA, Troeger C, Blacker BF, et al. Morbidity and mortality due to shigella and enterotoxigenic Escherichia coli diarrhoea: the Global Burden of Disease Study 1990–2016. The Lancet Infectious Diseases 2018; 18:1229–1240.

2. Yousafzai MT, Cornick J, Yori PP, et al. The incidence and antimicrobial resistance of Shigella-attributable diarrhoea in young children in low-income and middle-income countries from the multicountry Enterics for Global Health (EFGH) Shigella Surveillance Study: a prospective, facility-based hybrid surveillance study. The Lancet Global Health 2026; 14:e749–e761.

3. Ahmed N, Sanogo D, Jallow M, et al. Costs and Cost Drivers Of Shigella Medically Attended Diarrhoea: Results from the Enterics for Global Health (EFGH) Study. 2025; Available at: https://papers.ssrn.com/abstract=5368712. Accessed 19 November 2025.

4. The HC, Rabaa MA, Thanh DP, et al. South Asia as a Reservoir for the Global Spread of Ciprofloxacin-Resistant Shigella sonnei: A Cross-Sectional Study. PLOS Medicine 2016; 13:e1002055.

5. WHO Global Antimicrobial Resistance and Use Surveillance System (GLASS). Global antibiotic resistance surveillance report 2025. 2025. Available at: https://www.who.int/publications/i/item/9789240116337. Accessed 2 November 2026.

6. WHO. WHO preferred product characteristics for vaccines against Shigella. 2021. Available at: https://www.who.int/publications/i/item/9789240036741. Accessed 2 November 2026.

7. Giersing BK, Isbrucker R, Kaslow DC, et al. Clinical and regulatory development strategies for Shigella vaccines intended for children younger than 5 years in low-income and middle-income countries. Lancet Glob Health 2023; 11:e1819–e1826.

8. World Health Organization. Immunization, Vaccines and Biologicals: Shigella. 2022. Available at: https://www.who.int/teams/immunization-vaccines-and-biologicals/diseases/shigella. Accessed 26 December 2026.

9. Pavlinac PB, Rogawski McQuade ET, Platts-Mills JA, et al. Pivotal Shigella Vaccine Efficacy Trials—Study Design Considerations from a Shigella Vaccine Trial Design Working Group. Vaccines (Basel) 2022; 10:489.

10. Bagamian KH, Puett C, Anderson JD, et al. Could a Shigella vaccine impact long-term health outcomes?: Summary report of an expert meeting to inform a Shigella vaccine public health value proposition, March 24 and 29, 2021. Vaccine X 2022; 12:100218.

11. Codi A, Rogawski McQuade E, Benkeser D. Estimating the impact of Shigella vaccines on growth outcomes and implications for clinical trial design. Vaccine 2026; 88:128908.

12. Anderson JD, Bagamian KH, Muhib F, et al. Potential impact and cost-effectiveness of future ETEC and Shigella vaccines in 79 low- and lower middle-income countries. Vaccine X 2019; 2:100024.

13. Anderson JD, Bagamian KH, Pecenka CJ, et al. Potential impact and cost-effectiveness of Shigella vaccination in 102 low-income and middle-income countries in children aged 5 years or younger: a modelling study. The Lancet Global Health 2023; 11:e880–e891.

14. Brennhofer SA, Platts-Mills JA, Lewnard JA, Liu J, Houpt ER, Rogawski McQuade ET. Burden of diarrhea and antibiotic use among children in low-resource settings preventable by Shigella vaccination: A simulation study. PLoS Med 2023; 20:e1004271.

15. Kotloff KL, Blackwelder WC, Nasrin D, et al. The Global Enteric Multicenter Study (GEMS) of Diarrheal Disease in Infants and Young Children in Developing Countries: Epidemiologic and Clinical Methods of the Case/Control Study. Clinical Infectious Diseases 2012; 55:S232–S245.

16. Powell H, Liang Y, Neuzil KM, et al. A Description of the Statistical Methods for the Vaccine Impact on Diarrhea in Africa (VIDA) Study. Clin Infect Dis 2023; 76:S5– S11.

17. Atlas HE, Conteh B, Islam MT, et al. Diarrhea Case Surveillance in the Enterics for Global Health Shigella Surveillance Study: Epidemiologic Methods. Open Forum Infect Dis 2024; 11:S6–S16.

18. Dodd R, Awuor AO, Bardales PFG, et al. Population Enumeration and Household Utilization Survey Methods in the Enterics for Global Health (EFGH): Shigella Surveillance Study. Open Forum Infectious Diseases 2024; 11:S17.

19. Omore R, Awuor AO, Ogwel B, et al. The Enterics for Global Health (EFGH) Shigella Surveillance Study in Kenya. Open Forum Infectious Diseases 2024; 11:S91–S100.

20. Keita AM, Doh S, Juma J, et al. The Enterics for Global Health (EFGH) Shigella Surveillance Study in Mali. Open Forum Infectious Diseases 2024; 11:S107–S112.

21. Conteh B, Badji H, Jallow AF, et al. The Enterics for Global Health (EFGH) Shigella Surveillance Study in The Gambia. Open Forum Infect Dis 2024; 11:S84–S90.

22. Feutz E, Biswas PK, Ndeketa L, et al. Data Management in Multicountry Consortium Studies: The Enterics For Global Health (EFGH) Shigella Surveillance Study Example. Open Forum Infect Dis 2024; 11:S48–S57.

23. Liu J, Garcia Bardales PF, Islam K, et al. Shigella Detection and Molecular Serotyping With a Customized TaqMan Array Card in the Enterics for Global Health (EFGH): Shigella Surveillance Study. Open Forum Infectious Diseases 2024; 11:S34–S40.

24. Ogwel B, Nyawanda BO, Onyando BO, et al. Temporal patterns and risk factors of diarrheal comorbidity among children aged < 5 years in rural western Kenya: Evidence from three consecutive enteric studies, 2008–2024. PLOS Global Public Health 2026; 6:e0005532.

25. WHO. Immunization, Vaccines and Biologicals: Shigella. 2022. Available at: https://www.who.int/teams/immunization-vaccines-and-biologicals/diseases/shigella. Accessed 13 November 2026.

26. Rogawski McQuade ET, Brennhofer SA, Elwood SE, et al. The impact of vaccines for diarrhoea on antibiotic use among children in five low-resource settings: a comparative simulation study. The Lancet Global Health 2024; 12:e1954–e1961.

27. Atkinson WL, Pickering LK, Schwartz B, Weniger BG, Iskander JK, Watson JC. General Recommendations on Immunization: Recommendations of the Advisory Committee on Immunization Practices (ACIP) and the American Academy of Family Physicians (AAFP). 2002. Available at: https://www.cdc.gov/mmwr/preview/mmwrhtml/rr5102a1.htm. Accessed 26 December 2026.

28. Qadri F, Khanam F, Liu X, et al. Protection by vaccination of children against typhoid fever with a Vi-tetanus toxoid conjugate vaccine in urban Bangladesh: a cluster-randomised trial. The Lancet 2021; 398:675–684.

29. Rogawski ET, Liu J, Platts-Mills JA, et al. Use of quantitative molecular diagnostic methods to investigate the effect of enteropathogen infections on linear growth in children in low-resource settings: longitudinal analysis of results from the MAL-ED cohort study. Lancet Glob Health 2018; 6:e1319–e1328.

30. Kasumba IN, Badji H, Powell H, et al. Shigella in Africa: New Insights From the Vaccine Impact on Diarrhea in Africa (VIDA) Study. Clin Infect Dis 2023; 76:S66– S76.

31. Rogawski McQuade ET, Liu J, Mahfuz M, et al. Epidemiology of Shigella species and serotypes in children: a retrospective substudy of the MAL-ED observational birth cohort study. Lancet Microbe 2025; 6:101064.

32. Kotloff KL, Nataro JP, Blackwelder WC, et al. Burden and aetiology of diarrhoeal disease in infants and young children in developing countries (the Global Enteric Multicenter Study, GEMS): a prospective, case-control study. The Lancet 2013; 382:209–222.

33. Chisenga CC, Bosomprah S, Simuyandi M, et al. Shigella-specific antibodies in the first year of life among Zambian infants: A longitudinal cohort study. PLOS ONE 2021; 16:e0252222.

34. Clemens JD, Stanton B, Stoll B, Shahid NS, Banu H, Chowdhury AK. Breast feeding as a determinant of severity in shigellosis. Evidence for protection throughout the first three years of life in Bangladeshi children. Am J Epidemiol 1986; 123:710–720.

35. Nasrin S, Haque MA, Palit P, et al. Incidence of Asymptomatic Shigella Infection and Association with the Composite Index of Anthropometric Failure among Children Aged 1–24 Months in Low-Resource Settings. Life 2022; 12:607.

36. Bagamian KH, Iv JDA, Blohm G, Scheele S. Shigella and childhood stunting: Evidence, gaps, and future research directions. PLOS Neglected Tropical Diseases 2023; 17:e0011475.

37. Rogawski ET, Liu J, Platts-Mills JA, et al. Use of quantitative molecular diagnostic methods to investigate the effect of enteropathogen infections on linear growth in children in low-resource settings: longitudinal analysis of results from the MAL-ED cohort study. The Lancet Global Health 2018; 6:e1319–e1328.

38. Carter AS, Steele D, Santosham M, Groome MJ, Garrett DO. Rotavirus Vaccines at 20 Years: Success, Challenges, and the Road Ahead. Vaccines 2026; 14:815.

39. Godfrey O, Zhang W, Amponsem-Boateng C, Bonney Oppong T, Zhao Q, Li D. Evidence of rotavirus vaccine impact in sub-Saharan Africa: Systematic review and meta-analysis. PLoS One 2020; 15:e0232113.

40. Jiang J, Yang Y, Zeng X, et al. Global Shigella epidemiology and vaccine coverage stratified by socioeconomic development levels, 1934–2025. Microbiology Spectrum 2026; 14:e02393–25.

41. Wiysonge C, Uthman MM, Ndwandwe D. Multilevel Analysis of Zero-Dose Children in Sub-Saharan Africa: A Three Delays Model Study. Vaccines 2025; 13:987.

42. Banjari MA, Alamri AA, Algarni AY, Abualjadayel MH, Alshardi YS, Alahmadi TS. How often do children receive their vaccinations late, and why? Saudi Med J 2018; 39:347–353.

